# Inflammatory Bowel Disease Patterns, Management Practices, and Clinical Decision-Making Barriers in Pakistan: A Mixed-Methods Study

**DOI:** 10.64898/2026.12.02.26369473

**Authors:** Om Parkash, Sana Syed, Abdullah Aslam, Shahzaib Khan, Amber Palla

## Abstract

**Background:** The incidence of inflammatory bowel disease (IBD) is increasing across South Asia; however, little is known regarding diagnostic and therapeutic practices in Pakistan. Our study aimed to evaluate gastroenterologists’ diagnostic and management practices for IBD in Pakistan.

**Methods:** This sequential explanatory mixed-methods study (October 2025–April 2026) comprised an electronic survey of gastroenterologists across Pakistan, one focus group discussion (FGD) and three asynchronous semi-structured interviews. Quantitative data were analysed using R software, and qualitative data were analysed using framework-informed thematic analysis.

**Results:** Of 73 respondents, most (82.2%; 60/73) reported diagnosing one to five new IBD cases per month and mostly encountered mild-to-moderate ulcerative colitis (UC). Crohn’s disease (CD) was reported less often, and all respondents identified abdominal tuberculosis (TB) as a diagnostic confounder. First-line UC treatment relied mainly on 5-aminosalicylic acid, often with corticosteroids.

Most clinicians estimated that steroid-refractory disease occurred in fewer than 10% (48.5%; 33/68) or 10–25% (38.2%; 26/68) of their IBD patients. Although 90.4% (66/73) reported escalating steroid-refractory disease to biologic therapy, Janus kinase (JAK) inhibitors were the most commonly prescribed advanced therapy for adult UC (42.5%; 31/73), followed by anti-tumour necrosis factor (TNF) agents (31.5%; 23/73). This preference reflected affordability, availability and oral administration.

**Conclusion:** Surveyed gastroenterologists in Pakistan encountered UC more often than CD, perceived IBD to be increasing and described intestinal TB as an important diagnostic confounder. Resource limitations shaped access to advanced therapies and monitoring, and oral JAK inhibitors were often favoured. These exploratory findings need confirmation in multicentre, patient-level studies.

**Lay Summary:** Surveyed gastroenterologists in Pakistan perceived inflammatory bowel disease to be increasing and reported ulcerative colitis more often than Crohn’s disease, which is hard to distinguish from intestinal tuberculosis. Cost and limited access shaped therapy choices, favouring oral JAK inhibitors.

## Introduction

Inflammatory Bowel Disease (IBD) is an inflammatory condition of the gastrointestinal tract that results from a complex interaction between genetic susceptibility, environmental triggers and an abnormal immune response ^1^. It is classified into two main types, namely ulcerative colitis (UC) and Crohn’s disease (CD)^2^, whereas 10-15% of patients are classified as having indeterminate colitis^3^. Although the incidence and prevalence of IBD have stabilized in many Western countries^4^, a rapid rise has been observed across South Asia ^5^. This increase has been linked to environmental transitions, increased antibiotic exposure, and dietary changes accompanying industrialization^6^.

Despite the growing burden of disease in developing countries, South Asian populations have historically remained underrepresented in IBD research, with limited information from Pakistan. The recent European Crohn’s and Colitis Organization (ECCO) consensus identifies substantial gaps in IBD care within low- and middle-income countries (LMICs), particularly regarding access to multidisciplinary care pathways, standardized management strategies, and region specific clinical evidence^7^. Country-specific data are needed to address these gaps, as current diagnostic and therapeutic recommendations are largely derived from Western populations^8, 9^. Direct application of these guidelines to resource-constrained settings with endemic tuberculosis (TB) is therefore difficult, and context-specific clinical data from South Asian populations and stronger regional collaboration are needed ^7, 10^ as also proposed by the South Asian IBD Alliance^11^. Published IBD data from Pakistan are limited to small single-centre reports describing the endoscopic and clinical characteristics of small patient cohorts ^5, 12–21^. However, little is known regarding the diagnostic and therapeutic practices for IBD in Pakistan, including the type of patients encountered by gastroenterologists, the perceived trends in disease presentation across different settings, and how local practice compares with international guidelines. Given this gap, our study aimed to evaluate the type and frequency of IBD cases encountered by gastroenterologists in Pakistan, and to explore their diagnostic and management practices, their alignment with international guidelines and the barriers influencing IBD care, using a survey and focus group discussions. These baseline findings can identify priorities for IBD research and support context-specific strategies to improve IBD care in Pakistan.

## 2. Materials and Methods

### 2.1. Study Design

This was a cross-sectional sequential explanatory mixed-method study conducted between October 2025 and April 2026. Quantitative data were collected using a structured electronic survey. The findings from the quantitative phase informed the subsequent qualitative data collection, which involved focus group discussions (FGDs) and asynchronous semi-structured interviews. The qualitative phase aimed to clarify, confirm and contextualize specific quantitative findings, particularly those that were unclear or required further exploration. Findings from both phases were integrated through narrative comparison during interpretation, in which areas of agreement and difference were examined and the qualitative data were used to explain the survey findings.

### 2.2. Settings and participants

Eligible participants included physicians with formal training in gastroenterology who were practicing in public or private healthcare institutions or private practice settings in Pakistan. The survey was administered electronically using Google Forms and was open to gastroenterologists practicing across all provinces of Pakistan. Participants were recruited through national gastroenterology WhatsApp and email forums, institutional contacts and professional networks using non-probability convenience sampling. Participation was voluntary. Although the survey was not designed to achieve national representativeness, recruitment through national gastroenterology forums was intended to capture representation from different practice settings and provinces across Pakistan. For FGD, gastroenterologists and gastroenterology fellows at the tertiary care hospital were invited. One FGD was conducted with ten participants, comprising six consultant gastroenterologists (ranging from Assistant Professor to Associate Professor) and four gastroenterology fellows. Three consultant gastroenterologists from outside the tertiary care hospital, who were unable to attend the live discussion, participated through asynchronous written semi-structured interviews. Figure 1 summarizes participant recruitment, survey completion and qualitative participation.

**Figure 1.**
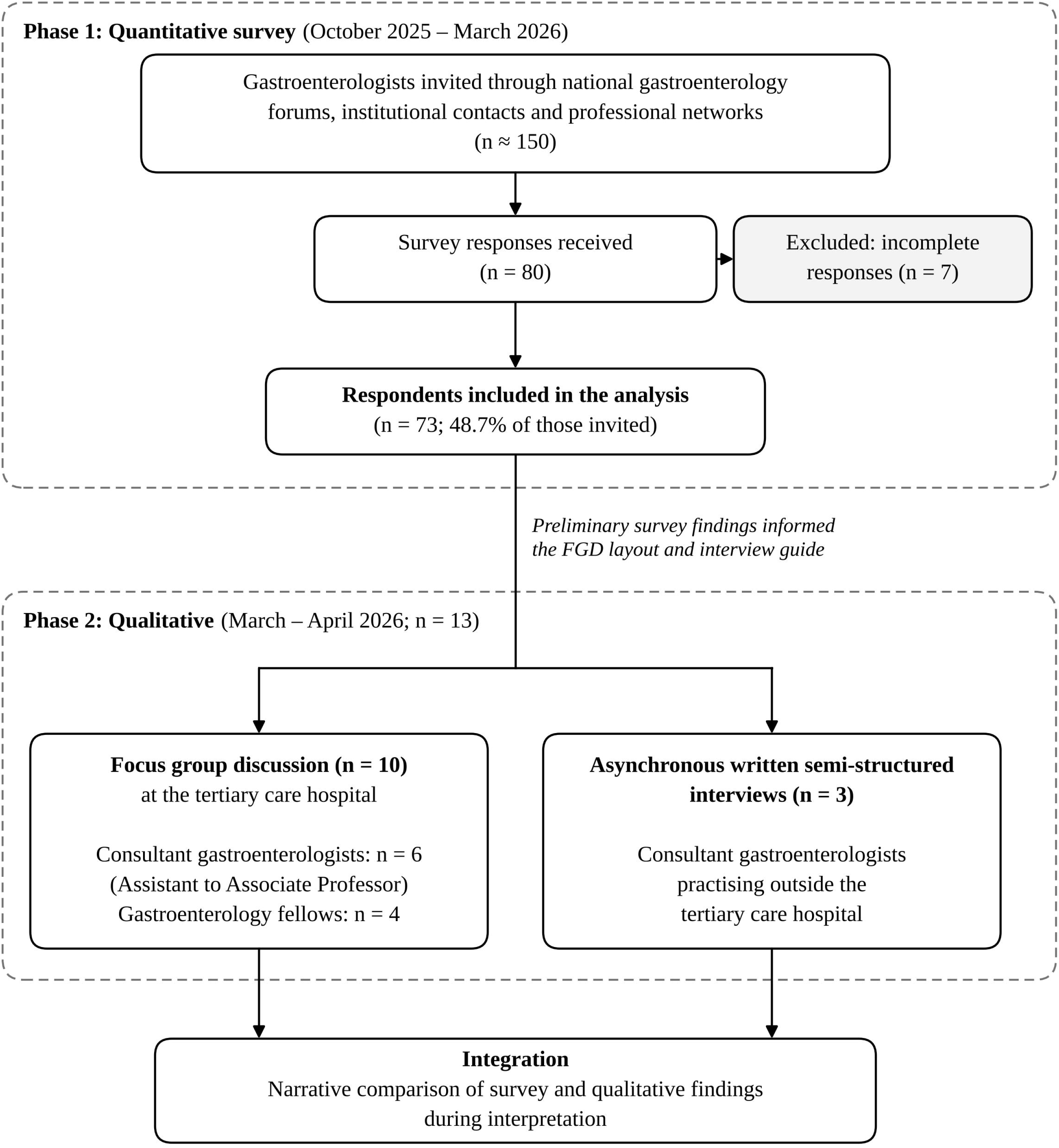
Study flow of the sequential explanatory mixed-methods design.

### 2.3. Survey Instrument

As no validated instrument specifically assessing real-world IBD diagnostic and treatment practices in LMIC settings was identified, a study-specific questionnaire was developed following review of IBD guidelines ^7, 22^ and literature addressing IBD care challenges in South Asia and other LMIC settings ^16, 23–26^.

The survey assessed gastroenterologists’ practice characteristics including years of experience, practice setting, and monthly IBD caseload and perceived disease trends. It also evaluated their prescribing patterns including treatment escalation for moderate to severe cases and adaptation of international guidelines for these aspects. Qualitative data were collected through the FGD and asynchronous semi-structured written interviews using open-ended guiding questions. Healthcare-system barriers to diagnostic and treatment access for IBD care, impact of socioeconomic status on optimal care, and reasons for specific escalation strategies in Pakistan were explored (see Text, Supplementary Data Content 1A, which shows our consolidated questionnaire). The survey instrument was pilot tested with three gastroenterologists to assess content accuracy and comprehension, and minor modifications were made accordingly. Layouts for interviews and FGD were developed following preliminary review of survey findings (see Text, Supplementary Data Content 1B, which shows our interview guide) (see Text, Supplementary Data Content 1C, which shows our FGD layout). The survey item on the most commonly prescribed therapy grouped biologics and Janus kinase (JAK) inhibitors under “biologic or immunotherapy”; in this manuscript, biologics (e.g. anti-tumour necrosis factor [TNF] agents) and small-molecule therapies (e.g. JAK inhibitors) are referred to collectively as advanced therapies.

### 2.4. Sample size and sampling

In the absence of a national registry of physicians managing IBD in Pakistan, estimates for population size were derived from College of Physicians and Surgeons Pakistan (CPSP) gastroenterology workforce data, suggesting approximately 250-400 gastroenterologists. The sample size was calculated with a 95% confidence level and 5% margin of error. In the absence of reliable, published data from Pakistan, the anticipated frequency of the outcome was set at 50%. The minimum calculated sample size was 188 respondents using OpenEpi version 3.01.

A non-probability convenience sampling strategy was employed to recruit gastroenterologists. Some selection bias may have occurred as the survey invitations were circulated by gastroenterologists within shared professional networks. In addition, the selected sample may represent more clinicians practicing in urban settings than those working in smaller or rural settings. However, the recruitment forums included gastroenterologists from multiple provinces, which allowed perspectives from different regions and practice settings to be captured. Recall bias was possible, as perceptions and practices were self-reported. Social desirability bias was also possible because invitations came from fellow gastroenterologists; to reduce this, responses were collected without personal identifiers and analysed in aggregate.

### 2.5. Data Collection and Analysis

The survey was administered electronically using Google Forms’ link through professional networks and institutional communication channels. Responses were collected anonymously, and participants were permitted to submit the survey only once. Survey responses were collected between October 2025 and March 2026, while FGDs and asynchronous written semi-structured interviews were conducted between March and April 2026.

Descriptive statistics were used to summarize participant characteristics and clinical practice patterns. Survey variables were primarily categorical and were summarized as frequencies and percentages, which were calculated using the number of respondents who answered each item as the denominator. As some items were optional, applied only to a subgroup, or were added after the initial version of the questionnaire, denominators varied across items and are reported for each item. Items permitting multiple responses are identified in the tables. Some responses regarding prescribing practices were open ended and therefore manually reviewed and grouped into clinically relevant therapeutic categories prior to descriptive frequency analysis. The prescribing practices and approach were explored in FGD and therefore descriptively interpreted in the context of severity-based therapeutic recommendations outlined in the European Crohn’s and Colitis Organization (ECCO) ^7, 22, 27, 28^ and American College of Gastroenterology (ACG) guidelines^8, 29^

Categorical data were analyzed using R software, while the qualitative component was used to further clarify and contextualize findings from the survey, explore unexpected observations, and capture additional perspectives not fully addressed in the survey instrument. Coding was therefore largely guided by issues identified from the survey findings, while additional themes and perspectives that emerged from participant narratives were also explored and presented. Two investigators independently reviewed the transcripts and written responses, generated initial codes, and grouped related codes into broader recurring themes. Any differences in coding were discussed until consensus was reached (see Excel sheet, Supplementary Excel 1, which summarises our coding of the FGD).

### 2.6. Use of AI

Artificial intelligence (AI)-assisted tools, including ChatGPT (OpenAI, San Francisco, CA, USA), were used to sort and categorise codes after two investigators had independently coded the de-identified transcripts, and for refinement of English language and manuscript conciseness. ChatGPT was not used to generate codes, all transcripts were de-identified before any text was entered, and AI-suggested groupings were verified by the investigators against the original transcripts. These tools were used solely as supportive aids and did not replace researcher-led analysis or interpretation.

### 2.7. Ethical Considerations

Ethical approval for the study was obtained from the Ethics Review Committee of our institute. This study was reported in accordance with the Strengthening the Reporting of Observational Studies in Epidemiology (STROBE) guidelines for cross-sectional studies. Participation was voluntary, no financial incentives were provided, and informed consent was obtained electronically via Google Form before participants could access the survey. Responses were anonymized and analyzed in aggregate to maintain confidentiality.

## 3. Results

This study comprised both quantitative and qualitative components. Around 150 gastroenterologists were contacted, of whom 80 responded; after exclusion of seven incomplete responses, 73 respondents were included in the analysis (response rate 48.7%). To further explore and contextualize findings emerging from the quantitative survey, an FGD (n = 10) and asynchronous interviews (n = 3) were conducted. Given the exploratory descriptive nature of the study, this sample was considered adequate to capture current clinical practices, although the lower-than-planned sample size limits the generalizability of the findings nationwide.

The FGD and interviews explained many of the reported clinical practices and identified factors that the structured questionnaire did not capture. Some findings converged with the survey responses, such as the predominance of UC and the diagnostic challenges associated with intestinal TB, whereas others revealed differences between reported treatment preferences and practical constraints.

### 3.1. Participant Characteristics

Participants represented a range of professional designations, levels of clinical experience and geographic regions across Pakistan (Table 1). The cohort predominantly comprised senior clinicians involved in both clinical care and academic practice, as academic appointments coexist with consultant roles in many tertiary-care institutions in Pakistan. Nearly half of participants had more than 10 years of clinical experience (49.3%; 36/73). Four provinces of Pakistan were represented in this cohort including Sindh, Punjab, Balochistan and Khyber Pakhtunkhwa (KPK) as well as representation from Islamabad, the capital territory of Pakistan. The largest share of responses came from Karachi (43.8%; 32/73), followed by Peshawar (11.0%; 8/73) and Quetta (6.8%; 5/73) (Table 1). Most participants practised in private (45.2%; 33/73) or mixed (39.7%; 29/73) settings, and 15.1% (11/73) in public institutions.

**Table 1.** Participant characteristics of survey respondents (n = 73)

| **Characteristic** | **Frequency No. (%)** |
|---|---|
| **Self identified Professional designation** |  |
| Consultant Gastroenterologist | 37 (50.7) |
| Assistant Professor | 16 (21.9) |
| Associate Professor | 10 (13.7) |
| Professor | 2 (2.7) |
| Paediatric Gastroenterologist | 1 (1.4) |
| Senior Registrar | 2 (2.7) |
| Medical Officer/Resident | 3 (4.1) |
| Professor of Medicine (incl. retired) | 2 (2.7) |
| **Years of experience** |  |
| <5 years | 13 (17.8) |
| 5–10 years | 24 (32.9) |
| >10 years | 36 (49.3) |
| **Geographic location** |  |
| Karachi | 32 (43.8) |
| Peshawar | 8 (11.0) |
| KPK* | 7 (9.6) |
| Quetta | 5 (6.8) |
| Islamabad/Rawalpindi | 5 (6.8) |
| Other regions | 16 (21.9) |

\*KPK = Khyber Pakhtunkhwa province. Karachi represents Sindh province, Quetta represents Balochistan province, and Islamabad represents Islamabad Capital Territory (ICT). KPK includes other cities in Khyber Pakhtunkhwa (e.g. Abbottabad, Bannu, Swabi). Other regions included Lahore, Hyderabad, Sukkur, Larkana, Dera Ghazi Khan and other cities in Sindh. Five free-text responses on years of experience from the initial questionnaire version were recoded into these categories.

### 3.2. Clinical Burden of IBD

The most commonly reported age at IBD diagnosis was 18-29 years (73.5%; 25/34), followed by adults aged 30-49 years (52.9%; 18/34) (Table 2). Among respondents managing paediatric IBD, the most frequently reported age group was 13-17 years (50.0%; 9/18), while very early-onset paediatric IBD was comparatively uncommon. Diarrhea and bloody stools were the most frequently reported symptoms in this cohort (64.7%; 22/34 each), followed by abdominal pain (58.8%; 20/34) and weight loss (38.2%; 13/34). Growth retardation and extraintestinal manifestations were less commonly reported. Paediatric gastroenterologists also reported increasing recognition of monogenic and immunodeficiency-associated IBD, which requires advanced diagnostic expertise and multidisciplinary evaluation.

**Table 2.** Clinical Characteristics and Trends in IBD Practice Among Gastroenterologists in Pakistan.

| **Variable** | **No. (%)** |
|---|---|
| **Usual age range at IBD diagnosis (n = 34)** |  |
| 18–29 years | 25 (73.5) |
| 30–49 years | 18 (52.9) |
| 13–17 years | 6 (17.6) |
| 50–64 years | 7 (20.6) |
| **Self-reported number of IBD cases diagnosed per month (n = 73)** |  |
| 1–5 cases/month | 60 (82.2) |
| 6–10 cases/month | 11 (15.1) |
| 11–20 cases/month | 1 (1.4) |
| >20 cases/month | 1 (1.4) |
| **Perceived trend in Crohn’s Disease frequency within practice (n = 73)** |  |
| No perceived increase | 44 (60.3) |
| Perceived increase | 29 (39.7) |
| **Paediatric IBD reported trend** |  |
| Encounter paediatric IBD patients (<18 years) (n = 34) | 18 (52.9) |
| Typical paediatric caseload: 1–5 patients/month (n = 18) | 11 (61.1) |
| Most commonly encountered paediatric age group: 13–17 years (n = 18) | 9 (50) |

Percentages were calculated using the number of respondents answering each respective question as the denominator. Questions regarding age at diagnosis permitted multiple responses; therefore, percentages may exceed 100%. Paediatric IBD analyses were limited to respondents reporting encounter with paediatric IBD patients. CD = Crohn’s disease; IBD = inflammatory bowel disease. IBD = Inflammatory Bowel Disease; CD = Crohn’s Disease.

Most respondents (82.2%; 60/73) reported diagnosing 1–5 new IBD cases per month. Similarly, among respondents managing paediatric IBD, 61.1% (11/18) reported encountering 1–5 paediatric cases per month (Table 2). During the FGD, clinicians described an increasing number of IBD cases, particularly among younger urban populations, although they perceived the overall burden to remain lower than in higher-incidence regions. One participant noted, “*Pakistan is not having that much IBD as other areas, but we are seeing that the number is increasing*” (FGD-#1).

Participants explained that physician-level caseloads may not reflect the overall institutional burden, particularly in tertiary care settings where several consultants manage parallel clinics and patients are distributed across physicians. One participant estimated that the cumulative institutional influx may reach *“50–60 patients per month” across several consultants* (FGD-#6). Referral patterns, consultant seniority, and differences between private and tertiary-care practices were also perceived to contribute to variation in individual physician-level caseloads. Participants further suggested that increasing recognition and diagnostic access may be contributing to the perceived rise in cases; however, one clinician described Pakistan as being in an “incidence acceleration phase” and anticipated that IBD patterns may change over time (FGD-#3). These accounts reflect clinicians’ perceptions and should not be interpreted as population-based estimates of incidence.

UC was reported more frequently than CD in routine practice. While 60.3% (44/73) of respondents reported no increase in CD cases within their practice, 39.7% (29/73) perceived an increase over time. All respondents (100%; 73/73) identified abdominal TB as a diagnostic confounder for CD. Qualitative findings were consistent with the reported predominance of UC, with one clinician estimating that 85 to 90% of cases were UC and 10-15% were CD.

During discussions, participants perceived IBD, particularly UC, to be more frequently encountered in urban and higher socioeconomic populations, partly attributing this to differences in dietary habits and access to fast food. One participant described observing fewer UC cases in public-sector practice compared with private tertiary-care settings (FGD-#1). One participant questioned the relevance of the reported protective association between smoking and UC, and participants discussed perceived differences in colorectal cancer (CRC) presentation in Pakistan, including fewer observed cases of longstanding UC-associated malignancy. These observations reflect clinicians’ perspectives and should not be interpreted as population-level epidemiological evidence.

When asked about disease severity patterns in UC, most respondents (56.2%; 41/73) reported commonly encountering moderate disease in routine clinical practice. Mild and severe UC were reported as often encountered by 26.0% (19/73) and 21.9% (16/73) of respondents, respectively. This suggests that case-mix varies across practice settings. Figure 2 shows the distribution of reported encounters with mild, moderate and severe UC and CD.

**Figure 2.**
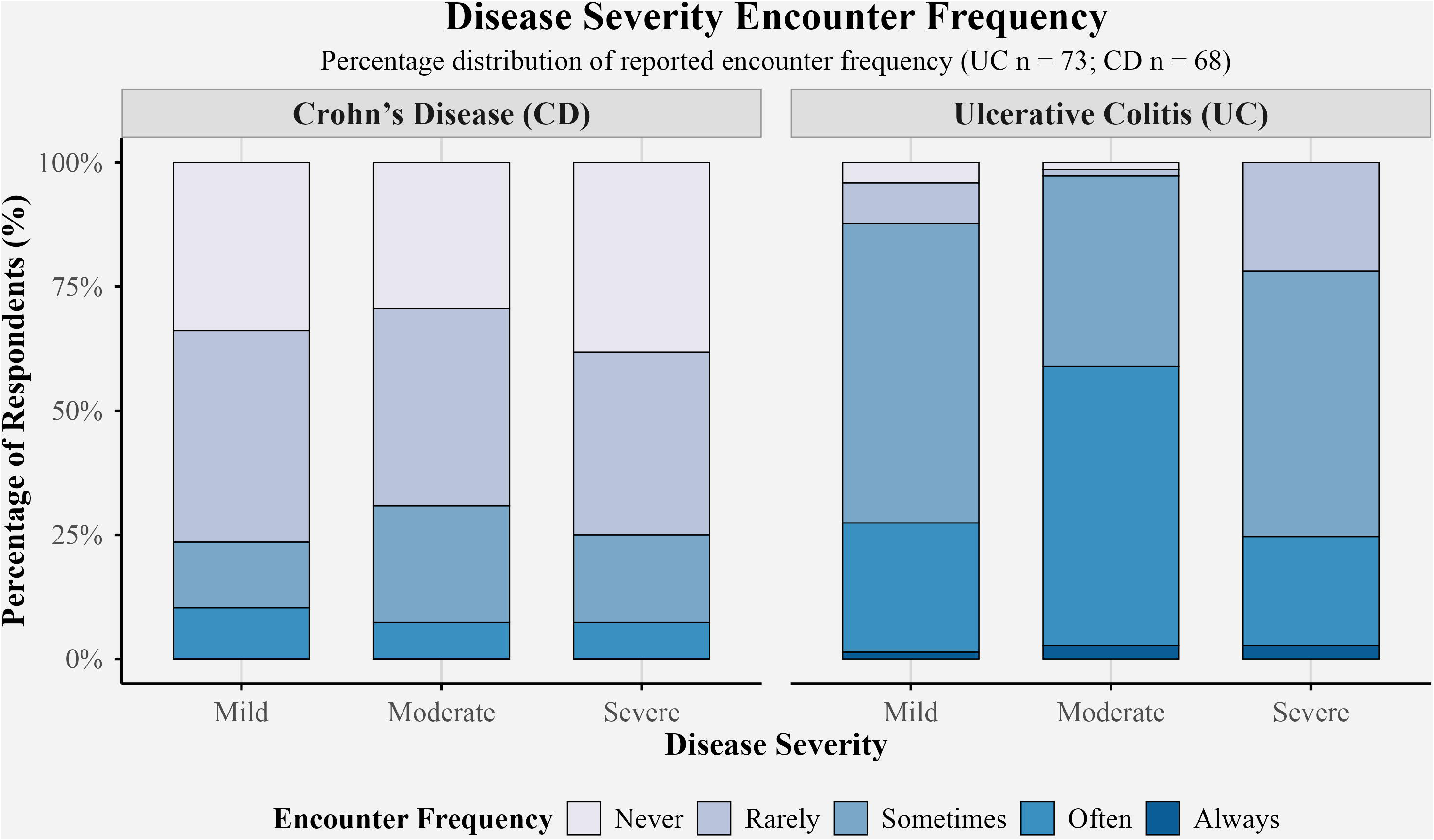
Frequency of respondent-reported encounters with mild, moderate, and severe ulcerative colitis (UC) and Crohn’s disease (CD) cases. Data represent the distribution of responses across encounter frequency categories (“Never”, “Rarely”, “Sometimes”, “Often”, and “Always”) for each disease severity subgroup. Percentages were calculated using the number of respondents answering each respective severity category as the denominator. All respondents completed UC severity items (n = 73); CD severity items were not included in the initial questionnaire version (n = 68).

### 3.3. Treatment Target, Practices and Guideline Alignment

Participants were also asked how they defined treatment success. Most participants responded that they aimed for combined clinical, endoscopic, and histologic remission (69.9%; 51/73). Smaller proportions primarily targeted clinical remission alone (28.8%; 21/73), endoscopic remission alone (11.0%; 8/73), or histologic remission alone (4.1%; 3/73) (multiple responses permitted). However, the FGD clarified that cost and compliance often prevent these targets from being pursued in practice. Affordability, access to therapy, feasibility of follow-up and local disease considerations influenced the choice of treatment. Physicians therefore did not follow a single guideline, and instead adapted selected recommendations to local healthcare realities. One participant described this as a *“hybrid guideline,”* explaining that *“we take some from the US, take some British, mix them with Pakistan, and see what is applicable to my patients”* (FGD-#2). Another participant similarly noted that *“availability, cost, follow-up…all these things have to be taken into account” before implementing guideline-based recommendations* (FGD-#5).

### 3.4. Treatment practices in IBD

Participants were asked which drugs they preferred at different levels of IBD severity. These items allowed open-ended responses, which were recoded into therapeutic categories (46– 50% of responses) and summarised in Table 3. The most frequently reported therapeutic strategy as first-line treatment for mild-to-moderate UC included rectal 5-aminosalicylic acid (5-ASA) with corticosteroids (32.9%; 24/73), followed by oral 5-ASA monotherapy (31.5%; 23/73). Oral 5-ASA combined with oral corticosteroids was also commonly reported (11.0%; 8/73), whereas smaller proportions described combined oral and rectal 5-ASA therapy, corticosteroid monotherapy, or inclusion of immunosuppressive agents. Overall, 56.2% (41/73) of respondents included a corticosteroid in their first-line regimen for mild-to-moderate UC. In contrast, corticosteroids were the most frequently reported initial therapy (58.9%; 43/73) for moderate to severe UC, with escalation to advanced therapies in refractory cases.

**Table 3.** Reported treatment practices and advanced therapy used for ulcerative colitis among surveyed gastroenterologists.

| **Treatment Category** | **No (%)** |
|---|---|
| **First-line treatment for mild to moderate ulcerative colitis (n = 73)** |  |
| Oral 5-ASA monotherapy | 23 (31.5) |
| Rectal 5-ASA plus corticosteroids | 24 (32.9) |
| Oral 5-ASA plus oral corticosteroids | 8 (11.0) |
| Other 5-ASA regimens (oral and/or rectal, or rectal alone) | 9 (12.3) |
| Oral corticosteroids alone or individualised/multiple regimens | 9 (12.3) |
| **Usual treatment for moderate to severe ulcerative colitis (n = 73)** |  |
| Corticosteroids | 43 (58.9) |
| Anti-tumour necrosis factor agents | 10 (13.7) |
| Immunomodulators | 8 (11.0) |
| Small-molecule inhibitors (JAK inhibitors) | 7 (9.6) |
| Other/combination approaches | 5 (6.8) |
| **Management of steroid-refractory disease (n = 73)** |  |
| Escalation to biologics | 66 (90.4) |
| Do not routinely initiate biologics | 7 (9.6) |
| **Most prescribed advanced therapies for ulcerative colitis (n = 73)** |  |
| Janus kinase inhibitors (small molecule) | 31 (42.5) |
| Anti-Tumour necrosis factor agents | 23 (31.5) |
| Other biologic therapies | 2 (2.7) |
| Do not prescribe advanced therapies | 11 (15.1) |
| Other responses | 6 (8.2) |

Percentages were calculated using the number of respondents answering each item as the denominator. Denominators varied because not all participants answered every question and some items permitted multiple responses. Therefore, percentages may not total 100%. Each respondent is counted once in each section.

For paediatric IBD, fewer responses were received, however 5-ASA therapy was the most commonly reported first-line treatment (50.0%; 13/26). Combined rectal 5-ASA and corticosteroid therapy was also reported by some participants (26.9%; 7/26). Smaller proportions reported oral corticosteroids (15.4%; 4/26) or rectal 5-ASA alone (7.7%; 2/26) as initial therapy.

When asked how frequently they encountered steroid-refractory IBD, 48.5% (33/68) of those who answered this item reported encountering such cases rarely (<10% of their IBD patients), while 38.2% (26/68) encountered them occasionally (10-25%); this item was added after the initial version of the questionnaire. In a subsequent yes/no question about proceeding to biologics, 90.4% (66/73) reported proceeding to biologic therapy in such cases, while 9.6% (7/73) reported that they did not. For patients refractory to both conventional therapy and biologics, the most commonly reported strategy was initiation of small-molecule therapy (38.4%; 28/73), followed by switching to another biologic class (26.0%; 19/73). Referral for surgical management was reported by 17.8% (13/73) of respondents, whereas enrollment in clinical trials, combination therapy, and supportive care was less frequently selected. In the qualitative data, clinicians recognised the therapeutic value of biologics, however affordability and access constraints influenced treatment selection, and some viewed oral JAK inhibitors as a practical option in the local context (Table 4).

**Table 4.** Consolidated themes from the focus group discussion and semi-structured interviews.

| **Major theme** | **Subtheme / Code** | **Representative quote** | **Interpretation and clinical implication** |
|---|---|---|---|
| 1. Increasing IBD burden | Rising number of IBD cases | “Yes, there has been a noticeable increase in the number of patients presenting with IBD over the past 5-10 years.” | Gastroenterologists perceived an increasing burden of IBD in clinical practice, suggesting both rising disease recognition and growing healthcare demands. |
|  | Improved diagnosis and awareness | “I think number is increasing as well as we are diagnosing it more frequently.” | Improved physician awareness and diagnostic access may be contributing to increased case identification. |
| 2. Diagnostic challenges and delays | Multiple prior consultations and misdiagnosis | “Many present with moderate disease activity… treated for IBS, infectious diarrhea, or even intestinal tuberculosis before the correct diagnosis is made.” | Delayed diagnosis and frequent misclassification point to a need for earlier referral pathways and greater awareness among frontline physicians. |
|  | Difficulty differentiating Crohn’s disease from intestinal tuberculosis | “Differentiating Crohn’s disease from intestinal tuberculosis remains a major diagnostic dilemma in Pakistan.” | Overlapping clinical features between Crohn’s disease and intestinal tuberculosis remain a major barrier to timely and accurate diagnosis. |
|  | Referral barriers and lack of awareness | “Lack of awareness and lack of referral by GP. Reluctance for colonoscopy.” | Limited awareness, delayed referral practices, and reluctance toward colonoscopy may contribute to delayed diagnosis and advanced disease presentation. |
| 3. Treatment practices and clinical decision-making | Treatment escalation based on disease activity and response | “Lack of response symptomatically, biochemically and endoscopically.” | Escalation decisions were largely guided by symptomatic, biochemical, and endoscopic response assessment. |
| 4. Biologic access, affordability and patient perceptions | Financial constraints and access limitations | “High cost of biologic medications.” | High treatment costs and limited insurance coverage restrict access to biologic therapy in Pakistan. |
|  | Affordability influences acceptance | “Patients with good socioeconomic status have no issues with biologics however poor socioeconomic status people can’t even afford it.” | Socioeconomic disparities substantially influence treatment acceptance, adherence, and access to advanced therapies. |
| 5. Long-term management and future research priorities | Follow-up and adherence difficulties | “Patient adherence to treatment, long-term follow-up and cost.” | Long-term disease monitoring and adherence remain challenging due to financial constraints and limited chronic care infrastructure. |
|  | Need for national registries and epidemiological studies | “Researchers should further explore the true epidemiology of IBD in Pakistan.” | Participants stressed the importance of national registries, epidemiological studies, and context-specific guidelines to improve IBD care in Pakistan. |

*Themes were consolidated from one focus group discussion involving 10 participants and three semi-structured interviews (total qualitative participants, n = 13). Representative quotations are presented verbatim to illustrate perspectives related to IBD diagnosis, management, and healthcare barriers in Pakistan.*

#### 3.4.1. Advanced therapy use in IBD

In a separate survey item on the most commonly prescribed advanced therapy for adult UC, JAK inhibitors were the most frequently reported (42.5%; 31/73), followed by anti-TNF agents (31.5%; 23/73). However, 15.1% (11/73) of respondents reported that they did not routinely prescribe advanced therapies (Table 3). Among respondents with experience of anti-TNF therapy (n = 61; 12 answered “not applicable”), most perceived favourable treatment outcomes in both UC and CD, with 83.6% (51/61) reporting good or very good clinical responses. Mixed responses were reported by 14.8% (9/61), whereas poor or partial responses were reported less frequently.

Biologic selection was influenced by several factors, and respondents could select more than one (Figure 3). Among the listed options, the most frequently reported consideration was efficacy for induction and maintenance of remission (64.8%; 46/71), followed by safety profile or risk of adverse effects (40.8%; 29/71) and local availability and supply of biologics (39.4%; 28/71). Cost and insurance coverage were also commonly identified as important considerations (36.6%; 26/71) along with patient preference and convenience (29.6%; 21/71). Additional factors included feasibility of monitoring and follow-up in resource-limited settings (25.4%; 18/71), physician familiarity with biologic agents (23.9%; 17/71), and comorbid conditions, including infection and TB risk (18.3%; 13/71).

**Figure 3.**
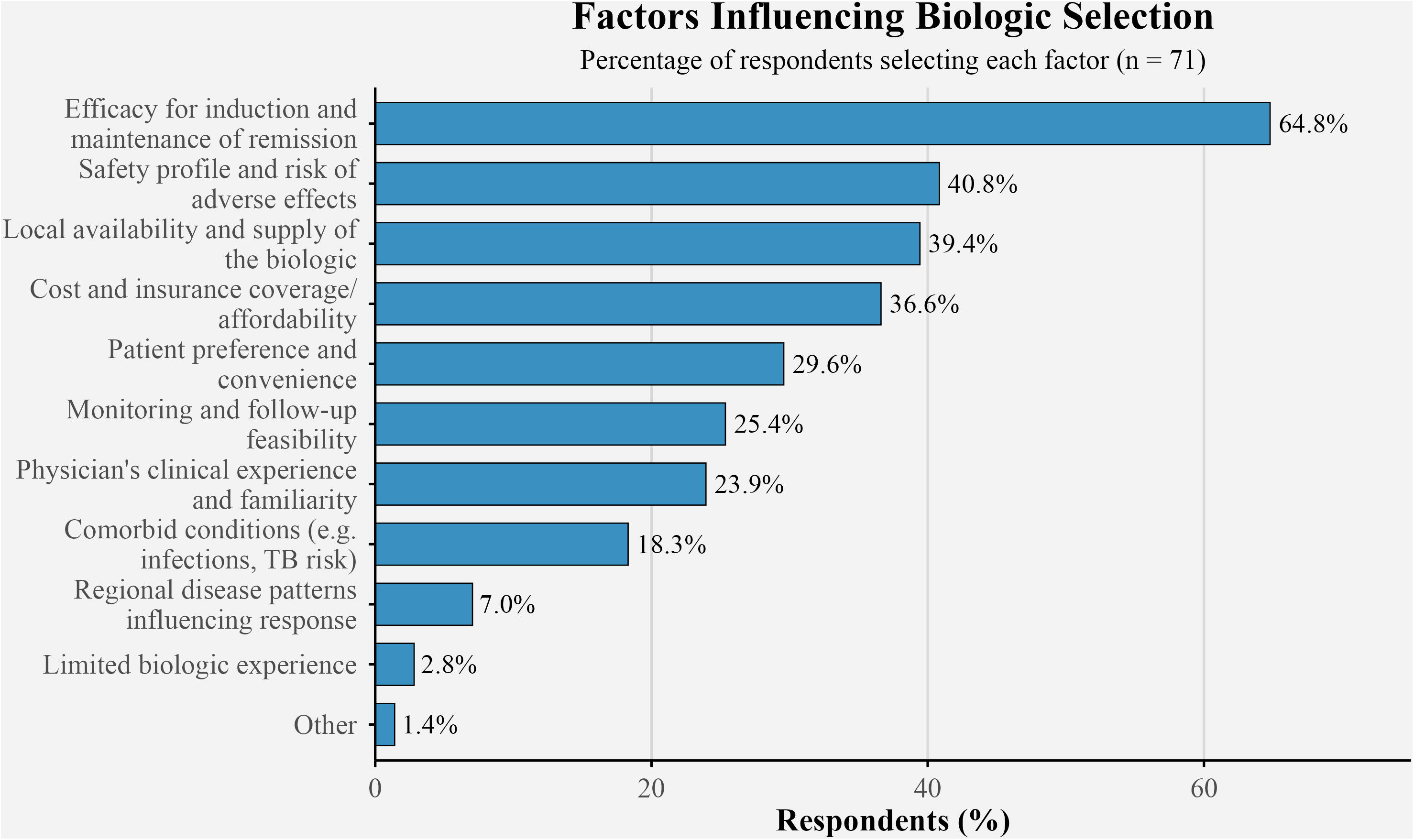
Factors Influencing Biologic Selection in IBD Management. Multiple responses were allowed. 71 participants responded to this question and were asked to select up to three factors. Respondents were permitted to select more than one factor; therefore, percentages do not total 100%. Free-text responses indicating limited experience with biologic therapies were grouped under “other responses related to limited biologic experience. IBD = Inflammatory Bowel Disease.

In contrast to the survey, the FGD identified cost as the strongest factor affecting biologic use. Although biologics were recognised as effective therapies, their routine use was restricted by affordability and inconsistent long-term access. One clinician estimated that *“99 percent of the patients cannot afford biologic therapy”* (FGD-#5). Interruptions in supply were also described as disrupting treatment continuity, with one clinician noting that “*patients may miss one and a half to two months of therapy because biologics were not consistently available” (FGD-#5).* Many participants therefore preferred to use several immunosuppressive therapies before escalating to biologics, with one participant explaining that they would *“go for one, two, three, four immunosuppressants before giving biologics” (FGD-#5)*.

Ease of administration, monitoring facilities and healthcare utilisation also affected the use and choice of advanced therapy. Participants therefore often preferred tofacitinib, an oral small-molecule JAK inhibitor, because it avoided the costs of infusion-based biologics. *“Tofacitinib…is easily available, it is in the form of oral tablet and…relatively cost-effective” (FGD-#2)*. In contrast, infusion-based therapies such as infliximab, although effective, carry additional indirect costs related to hospital visits and infusion facilities. Limited monitoring infrastructure in Pakistan further restricts these choices. One participant explained that *“we don’t have blood monitoring facility…to monitor biologics” (FGD-#6)*. Because of limited access to these tools, decisions on dose escalation, switching or discontinuation are often made empirically. Together with substantial socioeconomic disparities, this shapes whether biologics are used and which biologic is chosen. One participant shared, “*some patients travelled abroad for testing because they can afford it*, *whereas the rest of the country just can’t afford it*” (FGD-#6).

Latent TB was universally acknowledged as an important consideration before biologic initiation. Participants consistently reported performing baseline TB risk assessment and screening, including exposure history, chest imaging, and interferon gamma release assays where feasible, before initiating biologic therapy. Collectively, participants described IBD treatment pathways in Pakistan as highly individualized and continuously modified based on patient affordability, healthcare infrastructure, diagnostic access, and perceived treatment risks.

### 3.5. Delayed Diagnosis

Diagnostic uncertainty in IBD may be attributed to the multiple differential diagnoses that need to be considered in TB-endemic settings. The reasons for delayed diagnosis differ between UC and CD. UC is often confused with infectious or drug-induced colitis, whereas CD diagnosis involves complex diagnostic pathways and overlap of symptoms with other active complaints in our setting, including appendicitis and irritable bowel syndrome (IBS).

#### 3.5.1. Symptom overlap with alternative disorders

Participants acknowledged that although access to gastroenterologists and diagnostic procedures has expanded considerably in recent years, limited expertise and incomplete initial evaluation may still contribute to missed or delayed IBD diagnosis. For example, rectal bleeding is often attributed to hemorrhoids in primary care settings. One participant described this “timeline gap” as *“when someone presents with rectal bleeding and a proctoscopy shows hemorrhoids; they continue to be treated as hemorrhoids rather than being evaluated for full-blown UC through colonoscopy” (FGD-#7)*.

Overlap between IBS and CD also contributed to prolonged diagnostic uncertainty and delayed specialist evaluation, as both diseases often present with nonspecific gastrointestinal symptoms, *“IBS people have been having symptoms for 10 years and they are not screened for IBD” (FGD-#7).* The reverse also occurred, as one participant recalled a patient labelled as having CD on the basis of a stricture who later improved after treatment for depression-related IBS.

Participants also noted that even characteristic phenotypes such as fistulizing or stricturing disease may not reliably distinguish CD from intestinal TB and other mimicking conditions. One clinician explained that *“some cases you see the fistulizing disease, some cases you see the stricturing disease where you can keep high suspicion for Crohn’s disease”* (FGD-#4). Even so, clinicians described relying on a “trial of management” and repeated reassessment before reaching diagnostic certainty.

#### 3.5.2. CD as a diagnosis of exclusion

Compared with UC, the diagnosis of CD was considered substantially more uncertain and iterative. As a result, it is often prolonged. Participants explained that the diagnosis of CD is based on exclusion of other endemic and local diseases e.g. intestinal TB, non-steroidal anti-inflammatory drug (NSAID)-related injury, and other ileocecal disorders. If these are excluded, other causes are investigated. As one participant reflected, *“….if this is not TB…then how is this stricture forming?…then it has to be Crohn’s” (FGD-#6)*. This diagnosis of exclusion requires repeated investigations, which is why patients may feel “*stuck*”.

The location of symptoms was also considered to contribute to under-recognition of CD. One clinician believed that because both appendicitis and CD can present with right lower quadrant pain, appendectomy may miss some cases of underlying ileocecal CD. Limited access to small-bowel investigations such as enteroscopy and capsule endoscopy adds further to diagnostic delays. One participant reflected *“Crohn’s disease….is mostly a small bowel disease…and it’s very difficult to address through endoscopy” (FGD-#2)*.

#### 3.5.3. Diagnostic pathways for CD are more complicated than UC

Participants considered the diagnosis of UC comparatively structured and easier to confirm, as standardised clinical frameworks are routinely used in its assessment. As one participant explained, *“you need a clinical history and an endoscopy biopsy for ulcerative colitis, and the biopsy will definitely diagnose” (FGD-#4).* In contrast, participants felt that CD remains in a diagnostic “grey region” until repeated investigations and longitudinal follow-up clarify the diagnosis. This iterative process delays diagnosis. As one participant stated, “*diagnosis of Crohn’s disease is very very difficult…we need clinical history, endoscopy, radiological imaging, stool studies, and then sometimes even clinical response before making the diagnosis .... for me, an average of three months is a diagnosis of Crohn’s disease” (FGD-#4)*.

#### 3.5.4. IBD diagnosis is delayed due to resource constraints and limited expertise

Affordability also delays the diagnosis of CD, as patients often first seek care in cheaper settings that lack advanced diagnostic facilities or expertise. By the time they reach a specialist, many have already undergone extensive investigations and empirical treatment, and some present with a “moon face” from repeated steroid exposure. As a result, tertiary care hospitals often see severe CD that requires surgical intervention.

Participants also suggested that the availability of advanced diagnostic procedures does not necessarily ensure appropriate care. One participant gave the example, *“(patients may increasingly) get the colonoscopy done whether it’s indicated or not and still missing out on diagnosis”* (FGD-#3). Concerns were also raised regarding variability in procedural expertise, particularly with increasing numbers of junior physicians performing endoscopic procedures in routine practice. Collectively, participants perceived that these factors contribute to delayed diagnosis of IBD in Pakistan.

### 3.6. Priorities for IBD care in Pakistan

The survey also asked participants how IBD care in Pakistan could be improved. The most frequently selected priorities were enhanced physician training and capacity building (66.2%; 47/71), development of locally adapted clinical guidelines (59.2%; 42/71), improved patient education and support programs (56.3%; 40/71), and better infrastructure for long-term monitoring and follow-up (40.8%; 29/71). Wider availability of biosimilars was also identified as an important need by 31.0% (22/71) of respondents.

These priorities were explored further in the FGD, where financial barriers were identified as one of the main obstacles to timely diagnosis and treatment. Participants indicated that although specialist services are increasingly available in urban settings, access to care depends strongly on affordability. They explained that although some patients can afford repeated consultations, investigations, and medications, many frequently modify treatment or discontinue care because of financial limitations. As one participant explained, “*patients might switch to alternatives because of cost-related constraints*” (FGD-#3). The qualitative findings are summarised in Table 4.

## 4. Discussion

To our knowledge, our study is one of the first to describe contemporary IBD care in Pakistan from the perspective of gastroenterologists. Participating clinicians perceived an increasing burden of IBD in Pakistan, including emerging cases of CD and increasing recognition of paediatric disease. Clinicians most commonly reported diagnosis at 18–29 years of age, while disease severity at diagnosis varied from mild to moderate; however, clinicians working in tertiary-care centres frequently encountered more severe UC and CD presentations, often attributed to delayed diagnosis and referral pathways. Major barriers identified across both quantitative and qualitative findings included delayed diagnosis, difficulty differentiating CD from intestinal TB, heterogeneity in diagnostic and therapeutic resources, financial limitations affecting both diagnostic and treatment access, and limited IBD-focused awareness and training.

Most gastroenterologists reported diagnosing approximately 1-5 new IBD cases per month within their individual clinical practice. While this observation may partly reflect underdiagnosis, delayed referrals, and differences in healthcare access, FGDs further clarified that these figures reflected individual physician-level burden rather than institutional caseloads, as multiple gastroenterologists often managed parallel referral streams within tertiary-care centres. Despite the perceived increase in IBD burden, clinicians also perceived that Pakistan may currently be in an early phase of the epidemiological transition observed in newly industrializing regions, with a comparatively lower apparent burden than that currently reported from other South Asian regions such as India^30^.

Although this interpretation remains speculative, clinicians perceived that Pakistan may follow a similar trajectory over the coming years as disease recognition, urbanization, referral pathways, and access to specialist care continue to evolve. Published Pakistani tertiary-care studies have reported increasing numbers of IBD cases over recent decades; however, these studies differ in centre, duration, population, age group and IBD subtype, and cannot establish an epidemiological trend (see Table, Supplementary Table 1, and figure, Supplementary figure 1, which summarize published reports of IBD cases in Pakistan from 1988–2024)^13, 15, 17, 19, 31–35^.

Disease patterns may also differ across regions within South Asia^5^. While recent literature, largely dominated by Indian cohorts, describes increasing CD burden and disease phenotypes resembling Western populations, clinicians participating in our study reported lower physician-level caseloads, predominance of UC, and comparatively fewer steroid-refractory cases in routine practice. These differences should be interpreted cautiously, as much of the currently available South Asian literature is derived from tertiary-care and registry-based cohorts^5^, whereas our findings reflect broader clinician-reported patterns. Variations in referral pathways, disease recognition, healthcare access, and case ascertainment may therefore partly contribute to these differing observations across the region.

Therapeutic preferences also differed from those reported elsewhere in South Asia. Although broader South Asian literature ^10^ continues to report substantial corticosteroid exposure in IBD management, biologic therapies, particularly anti-TNF agents, remain frequently represented in moderate-to-severe and tertiary-care cohorts. In contrast, clinicians in our study more commonly reported the use of JAK inhibitors, particularly tofacitinib, among advanced therapies for UC. This may reflect adaptation to resource constraints, where oral administration, affordability, infusion logistics and access to monitoring can influence treatment decisions. Participants also reported limited access to therapeutic drug monitoring (TDM) for biologics, so many dosing decisions were guided by clinical response alone. According to our participants, affluent patients have these tests performed abroad. This points to inequitable access to precision IBD care in Pakistan. Many reports from South Asia also describe tofacitinib use predominantly in severe or steroid-refractory UC^36, 37^, whereas clinicians in our cohort appeared to describe broader use in routine practice. Although these observations are clinician-reported rather than prospectively measured outcomes, they raise important questions regarding potential differences in disease behavior and therapeutic responsiveness in Pakistani IBD populations; however, clinician estimates cannot establish such differences, and this observation should be considered hypothesis-generating. Longitudinal clinical and epidemiological data specific to the Pakistani population are therefore needed before broader regional trends can be generalised across South Asia.

The preference for JAK inhibitors described by our participants may be attributed to several practical factors. Tofacitinib is an oral small molecule and therefore does not require infusion facilities, day-care admission or repeated hospital visits, all of which add indirect costs to infliximab therapy. Participants also described tofacitinib as more consistently available and relatively affordable compared with infusion-based biologics. Monitoring burden is a further consideration. Anti-TNF therapy is ideally guided by TDM, which our participants reported to be largely inaccessible, whereas monitoring of JAK inhibitors relies on routine blood counts, liver function tests and lipid profiles that are widely available. This convenience should be weighed against the safety profile of JAK inhibitors, including herpes zoster, venous thromboembolism and cardiovascular risk in older patients^38^, and the need for latent TB screening in a TB-endemic setting.

Although our findings remain hypothesis-generating, our group is currently collating histological, endoscopic and clinical data on IBD patients from a tertiary care centre. These data will help build the local evidence needed to refine IBD guidelines for the Pakistani population.

Underreporting and delayed diagnosis were the main barriers to IBD care identified in our study. Of the many contributing factors, participants most frequently described misdiagnosis, uneven resources, limited knowledge and cultural reluctance towards invasive investigations. The most common example of UC misdiagnosis was rectal bleeding attributed to haemorrhoids. These findings are consistent with previous South Asian studies showing that limited resources complicate early diagnosis^5^. CD follows a more complex diagnostic pathway, and IBS is one of its differential diagnoses. Our participants described cases of CD in which nonspecific lower abdominal symptoms were initially attributed to IBS. These causes of delayed diagnosis are not limited to LMICs and have also been reported in high-resource settings^39, 40^. In LMICs, the diagnosis of CD is further complicated by the need to differentiate it from intestinal TB, as both conditions have very similar clinical presentations. These findings are consistent with previous reports, where diagnostic delay was attributed to differential diagnosis with TB^5^. These delays are compounded by affordability barriers in the resource-limited health system of Pakistan, as described by our participants and in previous LMIC reports^41^. This financial burden is further compounded by limited IBD-specific expertise among diagnosing physicians. Our participants therefore identified a need for IBD-focused physician training and better access to advanced diagnostic facilities in Pakistan.

Evidence from South Asian cohorts indicates an IBD phenotype similar to that seen in Western populations^5^. However, the conclusions from the currently available South Asian literature should be interpreted cautiously because they remain heavily dominated by data from India, with very limited representation from countries such as Pakistan, Bangladesh, and Afghanistan ^5, 7^. Although India and Pakistan are both TB-endemic LMICs, they differ in healthcare infrastructure, environmental exposures, infectious disease burden and access to specialist care.

Rather than adhering strictly to a single international guideline, participants reported selectively adapting recommendations to local realities. They referred to this as a “hybrid guideline” approach. Table 5 compares the reported practices with current international recommendations and shows where local resource constraints appeared to drive the differences. ^7, 22^

**Table 5.** Reported practices compared with current international recommendations and local resource-related drivers of difference.

| **Domain** | **International recommendation** | **Reported practice in this study** | **Local resource-related drivers of difference** |
|---|---|---|---|
| **First-line therapy, mild-to-moderate UC** | Oral 5-ASA (≥2 g/day) combined with rectal 5-ASA; systemic corticosteroids reserved for non-response<sup>22, 29</sup> | Rectal 5-ASA plus corticosteroids 32.9%; oral 5-ASA alone 31.5%; any corticosteroid in the first-line regimen 56.2% | Late specialist presentation after prior empirical steroid exposure; delayed referral pathways (FGD) |
| **Moderate-to-severe UC** | Systemic corticosteroids for induction; early advanced therapy if response is inadequate; thiopurines for maintenance rather than induction<sup>22, 29</sup> | Corticosteroids 58.9%; anti-TNF 13.7%; immunomodulators 11.0%; small molecules 9.6% | Cost of advanced therapy; step-up sequencing through immunosuppressants before biologics (FGD) |
| **Steroid-refractory UC** | Escalation to advanced therapy (anti-TNF, vedolizumab, ustekinumab, JAK inhibitors or S1P modulators)<sup>5, 22, 29</sup> | Escalation to biologics 90.4% | Affordability and interrupted drug supply leading to treatment gaps (FGD) |
| **Choice of advanced therapy** | Positioned by efficacy, safety and patient factors; JAK inhibitors after assessment of cardiovascular, thromboembolic and infection risk<sup>22</sup>, <sup>38</sup> | JAK inhibitors 42.5%; anti-TNF 31.5%; efficacy the most frequently selected factor (64.8%) | Oral route avoids infusion facilities and admission; lower overall cost; cost dominant in FGD |
| **Treatment targets** | Clinical response and remission in the short term; clinical remission and endoscopic healing in the long term; histological healing not a formal target<sup>22, 42</sup> | 69.9% aimed for combined clinical, endoscopic and histological remission | Cost and compliance limit repeat endoscopy; limited availability and cost of faecal calprotectin<sup>43</sup> |
| **Therapeutic drug monitoring** | Reactive TDM to guide anti-TNF dose optimisation or switching<sup>22, 29</sup> | Limited access reported; dose decisions largely empirical; some patients tested abroad (FGD) | No routine local assay for drug levels or anti-drug antibodies |
| **Screening before advanced therapy** | Latent TB screening before anti-TNF or JAK inhibitor therapy<sup>28</sup> | Universally reported (exposure history, chest imaging, IGRA where feasible) (FGD) | Consistent with guidance; heightened caution in a TB-endemic setting |
| **Differentiating CD from intestinal TB** | Structured assessment of clinical, endoscopic, histological and radiological features; empirical anti-tuberculous therapy where uncertainty persists in TB-endemic settings<sup>7, 10</sup> | All respondents (100%) reported abdominal TB as a diagnostic confounder; diagnosis by exclusion and “trial of management” (FGD) | TB endemicity; limited small-bowel imaging and enteroscopy; cost of investigations |
| **Access to affordable therapy** | Biosimilars recommended to reduce cost and widen access in resource-limited settings<sup>7, 43</sup> | Wider biosimilar availability prioritised by 31.0% | Drug cost, limited insurance coverage and supply |

Reported practice figures are from the survey (n = 73; biologic selection factors n = 71) unless marked FGD (focus group discussion and interviews). 5-ASA, 5-aminosalicylic acid; CD, Crohn’s disease; IGRA, interferon-gamma release assay; JAK, Janus kinase; S1P, sphingosine-1-phosphate; TB, tuberculosis; TDM, therapeutic drug monitoring; TNF, tumour necrosis factor; UC, ulcerative colitis.

This adaptation was most evident in biologic prescribing, where cost, inconsistent availability, logistical barriers and difficulties with long-term monitoring limited their use despite their acknowledged effectiveness in moderate-to-severe disease. Similar cost-driven restrictions on biologic use have been described in other LMICs ^7^.

In our setting, despite perceived awareness of guideline-recommended treatment strategies, many clinicians reported continued reliance on corticosteroids and immunomodulators before escalation to biologic therapy. Similar treatment patterns, influenced by cost, access limitations, and TB-related concerns, have also been reported in broader South Asian cohorts ^10, 21^.

These findings carry implications for IBD care in Pakistan and South Asia beyond individual clinical practice. Enhanced physician training was the most frequently identified priority among survey respondents, which is consistent with the diagnostic delays our participants attributed to limited IBD awareness at primary care level. Structured referral pathways for patients with persistent rectal bleeding or chronic diarrhoea may help shorten the diagnostic interval. At a health-system level, limited access to TDM and the cost of advanced therapies point to specific policy targets, including local TDM capacity, inclusion of biosimilars in public procurement and insurance schemes, and locally adapted guidelines that address the differentiation of CD from intestinal TB. A national IBD registry would also provide the patient-level epidemiological data that clinician-reported studies such as ours cannot supply, and regional collaboration through initiatives such as the South Asian IBD Alliance may support these goals^11^.

The current study has several limitations. Firstly, the findings were based on self-reported clinician experiences and practices. These may be subject to recall and response bias. There is a possibility of greater representation from urban settings as participants were recruited through professional networks and forums using convenience sampling. The study also had limited paediatric representation, and the final sample (n = 73) was lower than the calculated minimum of 188; with this sample, the margin of error for a proportion of 50% is approximately ±10% rather than the planned ±5%, which limits the precision and generalizability of the findings nationwide. Some survey items were added after the initial version of the questionnaire, so denominators varied across items. The qualitative data were drawn mainly from a single FGD at one tertiary care centre that included both consultants and fellows, and the presence of senior colleagues may have influenced the contributions of trainees. Therefore, the findings should be interpreted primarily within the context of the study sample and considered with appropriate caution when extrapolating them to the broader population.

The cross-sectional and exploratory design and the use of convenience sampling also limit causal interpretation of the observed practices and perceptions. Although full national representativeness cannot be assumed, gastroenterologists in the study were approached through national professional gastroenterology networks that included clinicians from multiple provinces across Pakistan. To our knowledge, this is one of the first multi-regional mixed-methods studies of IBD diagnostic and treatment practices in Pakistan, and it provides preliminary evidence on how IBD care is delivered in the country. The current findings may also be relevant to other TB-endemic South Asian settings where challenges related to TB burden, healthcare access, biologic affordability, and variability in specialist care continue to influence IBD management, although this requires confirmation.

## 5. Conclusion

Surveyed gastroenterologists in Pakistan reported encountering ulcerative colitis more frequently than Crohn’s disease, with a perceived increase in cases and intestinal tuberculosis remaining an important diagnostic confounder. The qualitative findings explained many of the reported practices and showed how resource limitations, affordability and access to advanced therapies and monitoring influence clinical decisions. These exploratory findings call for multicentre research to better characterise clinical practice and to inform context-specific strategies for IBD care in Pakistan.

## Acknowledgement

The authors thank the Department of Gastroenterology at our institute for facilitating this study and for their time and support.

## Data Availability

The data underlying this article are available from the corresponding author upon reasonable request. De-identified survey and qualitative datasets may be shared in accordance with institutional ethical approvals and participant confidentiality requirements.

## Declaration

The authors declare no conflict of interest for this study.

